# Evaluation of the performance of multiplex lateral flow assays in ambulatory patients presenting with acute respiratory symptoms in Hong Kong

**DOI:** 10.64898/2026.12.30.26371748

**Authors:** Caitriona Murphy, Loretta Mak, Samuel M. S. Cheng, Alan M. C. Au, Natalie W. S. Yu, Dennis K. M. Ip, Malik Peiris, Benjamin J. Cowling

## Abstract

**Background:** Multiplex lateral flow tests (LFTs) that simultaneously detect influenza A/B, SARS-CoV-2 and respiratory syncytial virus (RSV) are widely available, including over the counter. Independent evaluations of their diagnostic performance in real-world outpatient settings remain limited.

**Methods:** Between January 2024 and October 2026, 5,942 outpatients aged ≥6 months presenting with febrile acute respiratory illness were enrolled at a private clinic in Hong Kong. Participants were tested with one or more commercially available multiplex LFTs (Indicaid, Reagen, Alltest or Goldsite) performed by research staff, followed by RT-PCR. Sensitivity and specificity were calculated overall and stratified by cycle-threshold (Ct) value and prior home self-testing. Positive and negative predictive values were estimated across a range of prevalence levels.

**Results:** Of 5,287 participants who received at least one LFT, influenza A, influenza B and SARS-CoV-2 were detected by RT-PCR in 22.9%, 7.5% and 9.4% of participants, respectively. Sensitivity for influenza A was highest with Indicaid (89.5%, 95% CI 87.3– 91.4%) and lower with Alltest (76.9%), Goldsite (84.4%) and Reagen (73.3%). Sensitivity for SARS-CoV-2 was comparable between Indicaid (88.4%) and Alltest (88.5%). Specificity exceeded 98% for most virus–assay combinations. Sensitivity declined markedly at higher Ct values. After weighting for the sampling design, the estimated prevalence of RSV was 4.3%, at which the positive predictive value of the Indicaid assay was 26.7%.

**Conclusions:** Diagnostic performance of multiplex LFTs varied by brand and target pathogen and was strongly dependent on viral load. Negative results should be interpreted with caution and confirmed by RT-PCR when clinically indicated.

## BACKGROUND

Point-of-care diagnostic devices offer opportunities for the timely detection and management of infectious diseases, particularly in outpatient, community, and resource-limited settings, where rapid results can guide treatment decisions and infection-control measures [1]. Lateral flow tests (LFTs), also known as rapid antigen tests, detect pathogen-specific antigens and typically generate results within 15 minutes. Compared with reverse transcription-polymerase chain reaction (RT-PCR), the current reference standard, LFTs require less laboratory infrastructure, less training to use, and have a lower cost per test [2,3].

A wide range of commercial LFTs are now available for common respiratory viruses. Many are multiplex assays capable of detecting several pathogens from a single specimen [4–6]. While attractive for clinical use, the utility of these tests depends on their diagnostic accuracy. False-positive results may lead to unnecessary antiviral treatment or isolation, whereas false-negative results risk missed opportunities for infection control and onward transmission. Systematic reviews have shown that the sensitivity of rapid antigen tests for influenza is moderate and varies by age, specimen type, and viral subtype [7], while sensitivity for RSV can be higher in children than in adults, and can be lower when RT-PCR is used as the reference standard [8]. Performance can also be influenced by cross-reactivity with related pathogens and by the specificity and affinity of the antibodies used in the assay.

In Hong Kong, several brands of multiplex LFTs capable of detecting up to ten respiratory pathogens in a single test are readily available over the counter in pharmacies and convenience stores [9]. Despite their widespread accessibility, independent clinical evaluations of these multiplex assays remain limited, particularly head-to-head comparisons performed in real-world outpatient settings with stratification by viral load. The objective of the present study was to evaluate the diagnostic performance of four commercially available multiplex lateral flow tests for the detection of influenza A, influenza B, SARS-CoV-2 and RSV against RT-PCR in symptomatic outpatients in Hong Kong.

## METHODS

### Study participants

This study uses data from an ongoing surveillance study in Hong Kong that has a primary objective of evaluating influenza vaccine effectiveness among patients seeking care in a private outpatient clinic [9,10]. Participants were eligible if they were at least 6 months of age and presented with febrile acute respiratory illness, defined as at least two of the following seven symptoms within 3 days of symptom onset: fever ≥37.8°C, cough, sore throat, runny nose, headache, myalgia, and phlegm. Participants or their legal guardians completed a questionnaire to collect demographic information, vaccination history, and details of any testing performed before seeking care.

### Rapid test procedures

Participants were sampled using the LFT first with a swab from both nostrils followed by a pooled nasal and throat swab for subsequent RT-PCR testing at our central laboratory. Depending on stock availability, participants received one or more of the following four multiplex LFTs that had sufficient sample size for analysis: the INDICAID RESPIRATORY 6-in-1 Rapid Antigen Test (Phase Scientific International Ltd.), the SARS-CoV-2/RSV/ADV & Flu A/B Antigen Rapid Test Kit (Shenzhen Reagent Technology Co., Ltd.), the SARS-CoV-2 and Influenza A+B Antigen Combo Rapid Test (Hangzhou Alltest Biotech Co., Ltd.), and the SARS-CoV-2 & MP & RSV & ADV & Influenza A/B Antigen Kit (Colloidal Gold) (Goldsite Diagnostics Inc.). Throughout the paper these are referred to as Indicaid, Reagen,

Alltest, and Goldsite, respectively. All four assays detect influenza A, influenza B, and SARS-CoV-2. The Indicaid, Reagen, and Goldsite tests include RSV. All except Alltest also detect adenovirus, and Indicaid and Goldsite additionally detect *Mycoplasma pneumoniae*.

Nasal swabs were used for all LFTs, and all provided results within 15 minutes. Further product specifications are provided in Supplementary Table S1. LFTs were performed by research staff at the clinic. When two LFTs were performed, the tests were conducted in the following sequence: Indicaid, Goldsite, Reagen, then Alltest with both LFTs swabbing both nostrils. If a result was invalid (absence of a visible control line), a second test was performed. Because both LFTs used bilateral nasal swabs sequentially in a fixed order, the possibility of antigen depletion reducing residual viral load for the second test cannot be excluded. Participants with two consecutive invalid results were excluded from the analysis.

### Laboratory testing

Pooled nasal and throat swabs were tested at our central laboratory by RT-PCR for influenza (A and B) and SARS-CoV-2. In addition, samples from all LFT RSV positive patients and a randomly selected subset of LFT RSV negative patients were tested for RSV using RT-PCR. A standard 20 µL RT-PCR reaction was prepared containing 5 µL of 4X TaqMan Fast Virus 1-Step Master Mix (ThermoFisher), 0.5 µM forward primer, 0.5 µM reverse primer, 0.25 µM probe and 2 µL of the RNA. Amplification was performed on a ViiA7 Real-Time PCR system (ThermoFisher) under the following conditions: reverse transcription at 50 °C for 5 minutes, reverse-transcriptase inactivation at 95 °C for 20 seconds, followed by 40 cycles of denaturation at 95 °C for 5 seconds and annealing/extension at 58 °C (Influenza A/B and SARS-CoV-2) or 50 °C (RSV A/B) for 30 seconds. Primer and probe sequences have been published previously [9]. A Ct-value of <40 was determined positive and subsequently a false-positive result was defined as a positive result for a particular virus by LFT and a negative confirmatory RT-PCR result for that virus.

### Statistical analysis

Sensitivity and specificity of each LFT were estimated for influenza A, influenza B, SARS-CoV-2, and RSV using RT-PCR as the reference standard, with 95% confidence intervals calculated using binomial methods. Positive and negative predictive values were estimated across a range of prevalence values. Sensitivity was additionally stratified by Ct value for each virus. Because sequential swabbing might affect residual viral load, performance was also examined according to the number of prior self-tests performed at home before clinic attendance. All analyses were conducted in R version 4.6.1 (R Foundation for Statistical Computing, Vienna, Austria).

### Ethical approval

The study protocol was approved by the Institutional Review Board of the University of Hong Kong. Written informed consent was obtained for each participant and parental consent was obtained for participants below the age of 18 years.

## RESULTS

Between 5 January 2024 and 7 October 2026, 5,942 outpatients with febrile acute respiratory infection were enrolled. Males accounted for 43.0% of participants, 49.0% were children (<18 years), and 7.8% were aged ≥65 years (Table 1). All participants were tested for influenza and SARS-CoV-2 by RT-PCR. Influenza A was detected in 1,361 (22.9%) participants, influenza B in 447 (7.5%), and SARS-CoV-2 in 558 (9.4%). Of the 502 samples tested for RSV by RT-PCR, 100 (19.9%) were positive. After weighting to account for the sampling design (all LFT-positive samples plus a random subset of LFT-negative samples), the estimated prevalence of RSV in the study participants was 4.3%.

**Table 1.** Characteristics of study participants (N = 5,942)

| **Characteristic** | **n (%)** |
|---|---|
| Age group |  |
| 0–4 years | 1,048 (17.6%) |
| 5–11 years | 1,344 (22.6%) |
| 12–17 years | 521 (8.8%) |
| 18–39 years | 1,240 (20.9%) |
| 40–64 years | 1,326 (22.3%) |
| ≥65 years | 463 (7.8%) |
| Male sex | 2,555 (43.0%) |
| Days from symptom onset to testing |  |
| 0–24 hours | 3,124 (52.6%) |
| 25–48 hours | 1,072 (18.0%) |
| 49–72 hours | 1,696 (28.5%) |
| Within 3 days | 5,895 (99.2%) |
| Prior home self-testing | 1,209 (20.3%) |
| Any chronic medical condition | 869 (14.6%) |
| Cardiac disease | 136 (2.3%) |
| Respiratory disease | 41 (0.7%) |
| Diabetes | 151 (2.5%) |
| Other chronic conditions* | 111 (1.9%) |
| Influenza vaccination (current season) | 1,924 (32.4%) |
| COVID-19 vaccine doses received |  |
| 0 | 1,301 (21.9%) |
| 1–2 | 1,369 (23.0%) |
| ≥3 | 2,997 (50.4%) |
| RT-PCR positivity |  |
| Influenza A | 1,361 (22.9%) |
| Influenza B | 447 (7.5%) |
| SARS-CoV-2 | 558 (9.4%) |
| RSV (among tested) | 100/502 (19.9%)<sup>†</sup> |

\*Includes hepatic, renal, haematological and immunological conditions.
<sup>†</sup>RSV RT-PCR testing was performed on all LFT-positive samples and a random subset of LFT-negative samples (weighted prevalence estimated at 4.3%).

Among the 5,942 enrolled participants, 5,287 (89.0%) received at least one of the four LFTs included in this analysis; the remaining 655 (11.0%) received other LFTs not evaluated here. Indicaid was used most frequently (3,729 participants, 62.8% of those enrolled), followed by Alltest (1,763, 29.7%), Goldsite (150, 2.5%) and Reagen (80, 1.3%). These figures include participants tested with more than one LFT: 210 received both Alltest and Indicaid, 145 received both Goldsite and Indicaid, 78 received both Alltest and Reagen, and 2 received both Alltest and Goldsite. Full 2×2 counts used in the estimation of test performance below are provided in Supplementary Table S2.

The Indicaid test had an estimated sensitivity of 89.5% (95% CI: 87.3–91.4%) for detecting influenza A, higher than the point estimates for Alltest (76.9%, 95% CI: 72.6–80.9%), Goldsite (84.4%, 95% CI: 70.5–93.5%) and Reagen (73.3%, 95% CI: 44.9–92.2%). Specificity for influenza A was high across all assays (Table 2): Alltest 99.7% (95% CI: 99.2–99.9%), Indicaid 98.5% (95% CI: 98.0–99.0%), Goldsite 100% (95% CI: 96.5–100%) and Reagen 98.5% (95% CI: 91.7–100%). Sensitivity for influenza B was lower and more variable across assays, reflecting the smaller number of RT-PCR-positive cases (n = 447). Point estimates ranged from 62.5% (Reagen) to 92.3% (Indicaid), with wide confidence intervals for the assays with limited sample size. Specificity remained high (>98%) for three of the four LFTs.

**Table 2:** Sensitivity and specificity of four LFT brands by virus.

| **Virus, Test name** | **Sensitivity** |  | **Specificity** |  |
|  | **%** | **95% CI** | **%** | **95% CI** |
|---|---|---|---|---|
| **Influenza A** |  |  |  |  |
| Indicaid | 89.5 | 87.3 to 91.4 | 98.5 | 98.0 to 99.0 |
| Alltest | 76.9 | 72.6 to 80.9 | 99.7 | 99.2 to 99.9 |
| Goldsite | 84.4 | 70.5 to 93.5 | 100 | 96.5 to 100 |
| Reagen | 73.3 | 44.9 to 92.2 | 98.5 | 91.7 to 100 |
| **Influenza B** |  |  |  |  |
| Indicaid | 92.3 | 88.4 to 95.2 | 98.1 | 97.6 to 98.5 |
| Alltest | 82.4 | 76.1 to 87.7 | 97.9 | 97.1 to 98.6 |
| Goldsite | 85.7 | 57.2 to 98.2 | 99.3 | 96.0 to 100 |
| Reagen | 62.5 | 24.5 to 91.5 | 91.7 | 82.7 to 96.9 |
| **SARS-CoV-2** |  |  |  |  |
| Indicaid | 88.4 | 84.3 to 91.8 | 99.9 | 99.7 to 100 |
| Alltest | 88.5 | 83.0 to 92.8 | 99.9 | 99.5 to 100 |
| Reagen | 80.0 | 44.4 to 97.5 | 98.6 | 92.3 to 100 |
| **RSV** |  |  |  |  |
| Indicaid | 94.7 | 88.0 to 98.3 | 88.4 | 84.1 to 91.9 |

Sensitivity for SARS-CoV-2 was comparable among the assays with adequate sample size: Alltest 88.5% (95% CI: 83.0–92.8%), Indicaid 88.4% (95% CI: 84.3–91.8%) and Reagen 80.0% (95% CI: 44.4–97.5%). Goldsite was excluded from the SARS-CoV-2 analysis because of very small numbers. Specificity exceeded 98% for each assay. For RSV, Indicaid had an estimated sensitivity of 94.7% (95% CI: 88.0–98.3%) and specificity of 88.4% (95% CI: 84.1–91.9%). The other three LFTs were not in use during periods when RSV was detected.

Positive and negative predictive values varied with prevalence (Table 3). At the observed prevalence of influenza A in the study participants (22.9%), the positive predictive value ranged from 93.5% (Reagen) to 100% (Goldsite) and the negative predictive value ranged from 92.5% (Reagen) to 96.9% (Indicaid). At a lower prevalence of 5%, positive predictive values fell to between 71.9% and 100% while negative predictive values remained above 98% for all assays. Predictive values for influenza B are not shown in Table 3 because of the smaller number of RT-PCR-positive cases and correspondingly wide confidence intervals around the sensitivity estimates. For SARS-CoV-2, positive predictive values were high across the prevalence range examined because of the high specificity of the assays (Table 3). At the estimated prevalence of RSV (4.3%), the positive predictive value of the Indicaid assay was 26.7% and the negative predictive value was 99.7%.

**Table 3.** Positive and negative predictive values of the four multiplex lateral flow tests at different prevalence levels.

| **Virus** | **Assay** | **Sensitivity** | **Specificity** | **Prevalence** | **PPV (%)** | **NPV (%)** |
|---|---|---|---|---|---|---|
| Influenza A | Indicaid | 89.5 | 98.5 | 5% | 75.9 | 99.4 |
|  |  |  |  | 10% | 86.9 | 98.8 |
|  |  |  |  | 20% | 93.7 | 97.4 |
|  |  |  |  | 22.9%* | 94.7 | 96.9 |
|  | Alltest | 76.9 | 99.7 | 5% | 93.1 | 98.8 |
|  |  |  |  | 10% | 96.6 | 97.5 |
|  |  |  |  | 20% | 98.5 | 94.5 |
|  |  |  |  | 22.9%* | 98.8 | 93.5 |
|  | Goldsite | 84.4 | 100 | 5% | 100 | 99.2 |
|  |  |  |  | 10% | 100 | 98.3 |
|  |  |  |  | 20% | 100 | 96.2 |
|  |  |  |  | 22.9%* | 100 | 95.6 |
|  | Reagen | 73.3 | 98.5 | 5% | 71.9 | 98.6 |
|  |  |  |  | 10% | 84.4 | 97 |
|  |  |  |  | 20% | 92.4 | 93.6 |
|  |  |  |  | 22.9%* | 93.5 | 92.5 |
| SARS-CoV-2 | Indicaid | 88.4 | 99.9 | 5% | 97.9 | 99.4 |
|  |  |  |  | 9.4%* | 98.9 | 98.8 |
|  |  |  |  | 20% | 99.5 | 97.2 |
|  | Alltest | 88.5 | 99.9 | 5% | 97.9 | 99.4 |
|  |  |  |  | 9.4%* | 98.9 | 99.8 |
|  |  |  |  | 20% | 99.6 | 97.2 |
|  | Reagen | 80.0 | 98.6 | 5% | 75.0 | 99.0 |
|  |  |  |  | 9.4%* | 85.6 | 98.0 |
|  |  |  |  | 20% | 93.4 | 95.2 |
| RSV | Indicaid | 94.7 | 88.4 | 2% | 14.2 | 99.9 |
|  |  |  |  | 4.3%* | 26.7 | 99.7 |
|  |  |  |  | 5% | 30 | 99.7 |
|  |  |  |  | 10% | 47.6 | 99.3 |

\*Observed prevalence among study participants. Prevalence for RSV was estimated as a weighted average to account for the random sampling of LFT negatives.
Abbreviations: PPV, positive predictive value; NPV, negative predictive value.

Sensitivity was higher at lower Ct values for all assays, particularly for influenza A and SARS-CoV-2 (Figure 1). For influenza A, sensitivity ranged from 85.7% to 99.6% at Ct <25 and from 15.5% to 66.8% at Ct >30. Alltest showed notably lower sensitivity at Ct >30 (15.5%, 95% CI: 8.0–26.0%), whereas Indicaid retained higher sensitivity in this stratum (66.8%, 95% CI: 60.7–72.5%).

**Figure 1.**
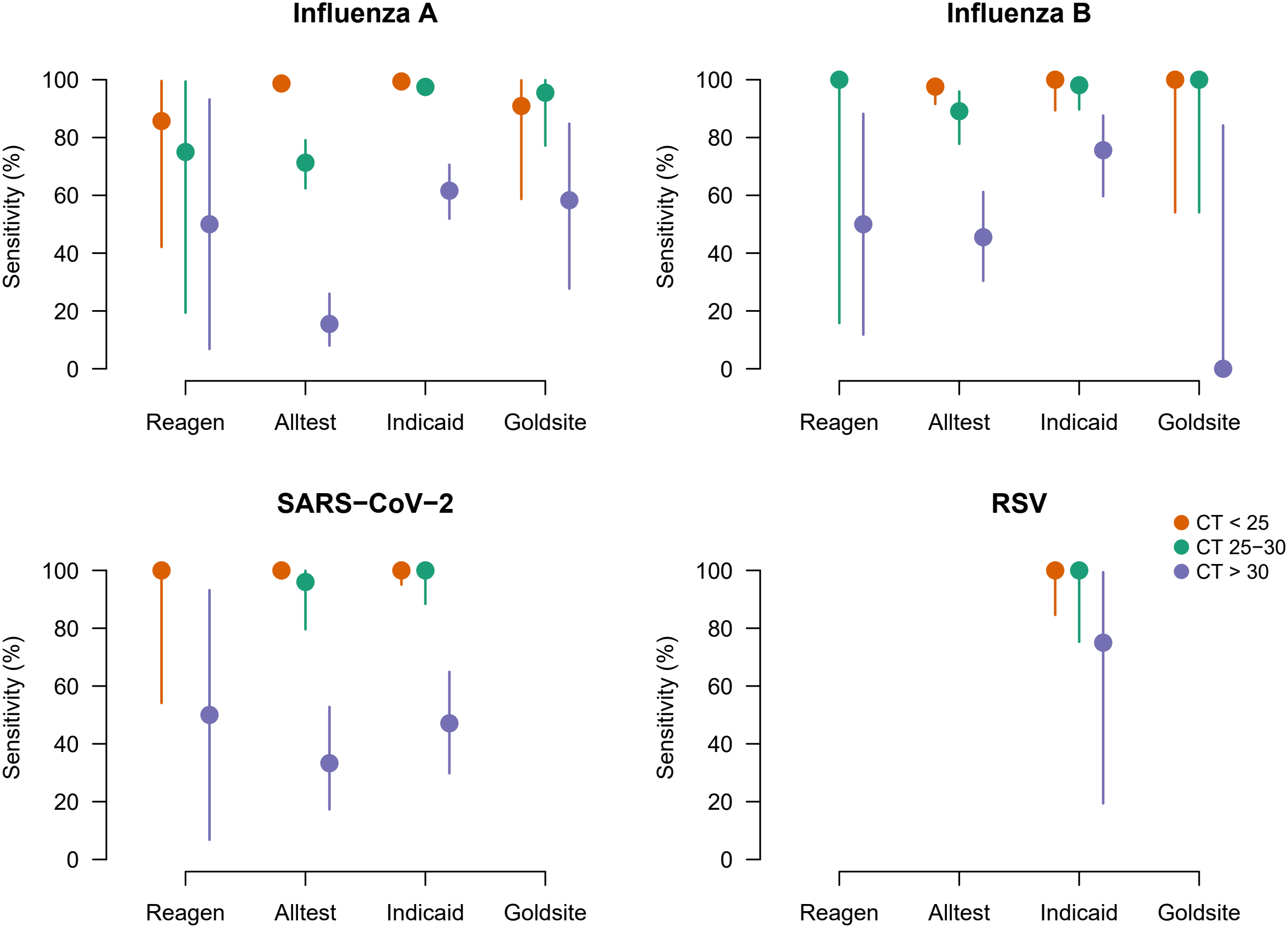
Estimated sensitivity of each lateral flow test compared with PCR as the gold standard with 95% confidence intervals, stratified by Ct-value.

Sensitivity stratified by the number of prior self-tests performed at home before clinic attendance showed no large or consistent differences across assays (Supplementary Figure S1). For influenza A detected by Indicaid, sensitivity was 89.0% (95% CI: 86.5–91.1%) among participants with no prior self-test, 93.4% (95% CI: 87.5–97.1%) after one prior test, and 90.9% (95% CI: 70.8–98.9%) after two prior tests. Corresponding estimates for Alltest were 76.7% (95% CI: 71.2–81.6%), 78.4% (95% CI: 70.4–85.0%) and 68.8% (95% CI: 41.3– 89.0%). Similar patterns were observed for influenza B and SARS-CoV-2.

## DISCUSSION

We evaluated the diagnostic performance of four commercially available multiplex lateral flow tests for the detection of influenza A, influenza B, SARS-CoV-2 and RSV in symptomatic outpatients and observed substantial variation between assays, particularly for influenza A, for which sensitivity ranged from 73.3% to 89.5%. Sensitivity was highest with Indicaid and lower with Alltest and Reagen. In contrast, sensitivity for SARS-CoV-2 was comparable between Indicaid and Alltest (88.4% and 88.5%, respectively). Specificity was high for most virus–assay combinations, although Indicaid showed lower specificity for RSV.

Previous evaluations of the Indicaid SARS-CoV-2 antigen test reported sensitivities of approximately 85% with high specificity [11,12], with performance strongly dependent on viral load [13]. Importantly, these studies evaluated the single-target SARS-CoV-2 assay rather than the six-in-one multiplex product assessed here. Similarly, evaluations of the Alltest SARS-CoV-2 assay reported variable sensitivity (e.g., 73.4% during the Omicron BA.4/BA.5 period), influenced by circulating variant and viral concentration [14,15]. Our previous evaluation of multiplex lateral flow tests in Hong Kong outpatients in 2023 reported sensitivities of >80% for influenza A and SARS-CoV-2, and >84% for RSV, with the

Goldsite assay [9]. Performance was higher in samples with greater viral loads. Independent evaluations of multiplex antigen tests remain relatively limited; one recent study of commercial multiplex assays reported variable sensitivity by pathogen and viral load [16], consistent with our findings.

The difference in influenza A sensitivity between Indicaid and Alltest, despite comparable performance for SARS-CoV-2, indicates that diagnostic performance cannot be assumed to be consistent across pathogen targets within the same multiplex assay. This difference was most pronounced at higher Ct values (Ct >30), where sensitivity was 66.8% for Indicaid but only 15.5% for Alltest. These findings may reflect differences in analytical sensitivity related to antibody selection, antigen recognition or assay design.

At the estimated prevalence of RSV in study participants (4.3%, weighted to account for the sampling design), the positive predictive value of the Indicaid assay was low (26.7%) while the negative predictive value remained high (99.7%). This illustrates the importance of considering local prevalence when interpreting positive multiplex LFT results.

Limitations of this study include the unbalanced sample sizes across assays (particularly the small numbers for Reagen and Goldsite), the restriction of RSV RT-PCR testing to all LFT-positive samples plus a random subset of LFT-negative samples, and the use of different swab types. Clinic testing was performed by research staff rather than by patients themselves, which may not fully reflect real-world self-testing performance. For example, in some outpatient clinics in Hong Kong, patients are encouraged to purchase LFTs, perform the tests themselves in the waiting room, and then show the result during their consultation to aid clinical decision making. Sequential swabbing might also have reduced residual viral load available for later tests, although the analysis of prior home self-testing did not show large effects. The long enrolment period spans multiple respiratory seasons, which strengthens generalizability but may introduce variation related to circulating strains and the types of tests used in different epidemic periods.

In conclusion, the multiplex LFTs evaluated here demonstrated high specificity and variable sensitivity that was correlated with viral load and differed by brand and pathogen target.

These results support the use of multiplex LFTs for rapid triage in symptomatic patients with higher viral loads, but underscore the need for caution when interpreting negative results, particularly at higher Ct values, and for confirmatory RT-PCR testing when clinical suspicion remains high. Independent evaluations of commercially available over-the-counter multiplex assays remain important for informing clinical and public-health use.

## ACKNOWLEDGMENTS

The authors thank Julie Au for technical support. This research was supported by the Health and Medical Research Fund, Health Bureau, The Government of the Hong Kong Special Administrative Region (grant no. INF-HKU-3). BJC is supported by the Theme-based Research Scheme (Project No. T11-712/19-N) of the Research Grants Council of the Hong Kong SAR Government.

## POTENTIAL CONFLICTS OF INTEREST

BJC consults for AstraZeneca, Fosun Pharma, GSK, Haleon, Moderna, Novavax, Pfizer, Roche, and Sanofi Pasteur. The authors report no other potential conflicts of interest.

## AUTHOR CONTRIBUTIONS

Caitriona Murphy: Methodology, Formal analysis, Investigation, Data curation, Writing – original draft, Visualization.

Loretta Mak: Investigation, Data curation, Project administration, Writing – review & editing.

Samuel M. S. Cheng: Investigation, Data curation, Laboratory testing, Writing – review & editing.

Alan M.C. Au: Laboratory testing, Writing – review & editing.

Natalie W.S. Yu: Laboratory testing, Writing – review & editing.

Dennis K. M. Ip: Writing – review & editing.

Malik Peiris: Writing – review & editing.

Benjamin J. Cowling: Conceptualization, Methodology, Supervision, Funding acquisition, Writing – review & editing.

All authors reviewed and approved the final manuscript.

## DATA AVAILABILITY

The data that support the findings of this study are available from the corresponding author upon reasonable request.

## DECLARATION OF GENERATIVE AI AND AI-ASSISTED TECHNOLOGIES

During the preparation of this work the authors used Grok (xAI) in order to assist with manuscript drafting, language editing, structural suggestions, and reference checking. After using this tool, the authors reviewed and edited the content as needed and take full responsibility for the content of the publication.

## Notes

### Author Declarations

The study protocol was approved by the Institutional Review Board of the University of Hong Kong.

haveI have followed all appropriate research reporting guidelines, such as any relevant EQUATOR Network research reporting checklist(s) and other pertinent material, if applicable.

