## Supplementary Materials for "Evaluation of the performance of multiplex lateral flow assays in ambulatory patients presenting with acute respiratory symptoms in Hong Kong"

Supplementary Table S1. Characteristics of rapid antigen tests evaluated in this study

| **Test name** | INDICAID combined 6-in-1 rapid antigen test | Hangzhou Alltest COVID-19 and influenza A&B combo RAT | Goldsite combined 6-in-1 rapid | Reagen 5-in-1 Combo RAT |
| --- | --- | --- | --- | --- |
| **Manufacturer** | Phase Scientific International Ltd. | Hangzhou Alltest Biotech Co., Ltd. | Goldsite Diagnostics Inc. | Shenzhen Reagent Technology Co., Ltd. |
| **Country of Origin** | Hong Kong SAR, China | Hangzhou, China | Shenzhen, China | Shenzhen, China |
| **Certification** | CE-marked IFU version | CE | CE-marked IVD product | CE-marked IVD product |
| **Recommended swab type** | Anterior nasal | Anterior nasal | Anterior nasal | Anterior nasal |
| **Format** | 3 wells test cartridge | 2 wells test cartridge | 3 wells test cartridge | 4 wells test cartridge |
| **Volume applied into card/cassette** | 3 drops into each sample well | 3 drops into each sample well | 3 drops into each sample well | 3 drops into each sample well |
| **Incubation** | 15 minutes | 10 minutes | 15 minutes | 15 minutes |
| **Readout** | Visual line-based; read at 15 minutes, not after 20 minutes | Visual line-based | Visual line-based | Visual line-based |

Supplementary Table S2. Raw 2×2 counts for each virus–assay combination compared to PCR test result as the gold standard

| Virus | Rapid antigen test | TP | FN | FP | TN | Total |
| --- | --- | ---: | ---: | ---: | ---: | ---: |
| Influenza A | Indicaid | 816 | 96 | 41 | 2,776 | 3,729 |
| | Alltest | 327 | 98 | 4 | 1,334 | 1,763 |
| | Reagen | 11 | 4 | 1 | 64 | 80 |
| | Goldsite | 38 | 7 | 0 | 105 | 150 |
| Influenza B | Indicaid | 240 | 20 | 67 | 3,402 | 3,729 |
| | Alltest | 150 | 32 | 33 | 1,548 | 1,763 |
| | Reagen | 5 | 3 | 6 | 66 | 80 |
| | Goldsite | 12 | 2 | 1 | 135 | 150 |
| SARS-CoV-2 | Indicaid | 275 | 36 | 5 | 3,412 | 3,728 |
| | Alltest | 162 | 21 | 2 | 1,578 | 1,763 |
| | Reagen | 8 | 2 | 1 | 69 | 80 |
| | Goldsite | 2 | 0 | 0 | 148 | 150* |
| RSV | Indicaid | 89 | 5 | 33 | 251 | 378 |
| | Reagen | 0 | 0 | 0 | 3 | 3[†] |
| | Goldsite | 0 | 0 | 1 | 11 | 12[†] |

*Goldsite was excluded from the main SARS-CoV-2 analysis because of very small numbers of PCR-positive samples.

[†]Reagen and Goldsite were not in use during periods when RSV was detected; counts are shown for completeness only.

TP = true positives (PCR+ / LFT+); FN = false negatives (PCR+ / LFT–); FP = false positives (PCR– / LFT+); TN = true negatives (PCR– / LFT–).

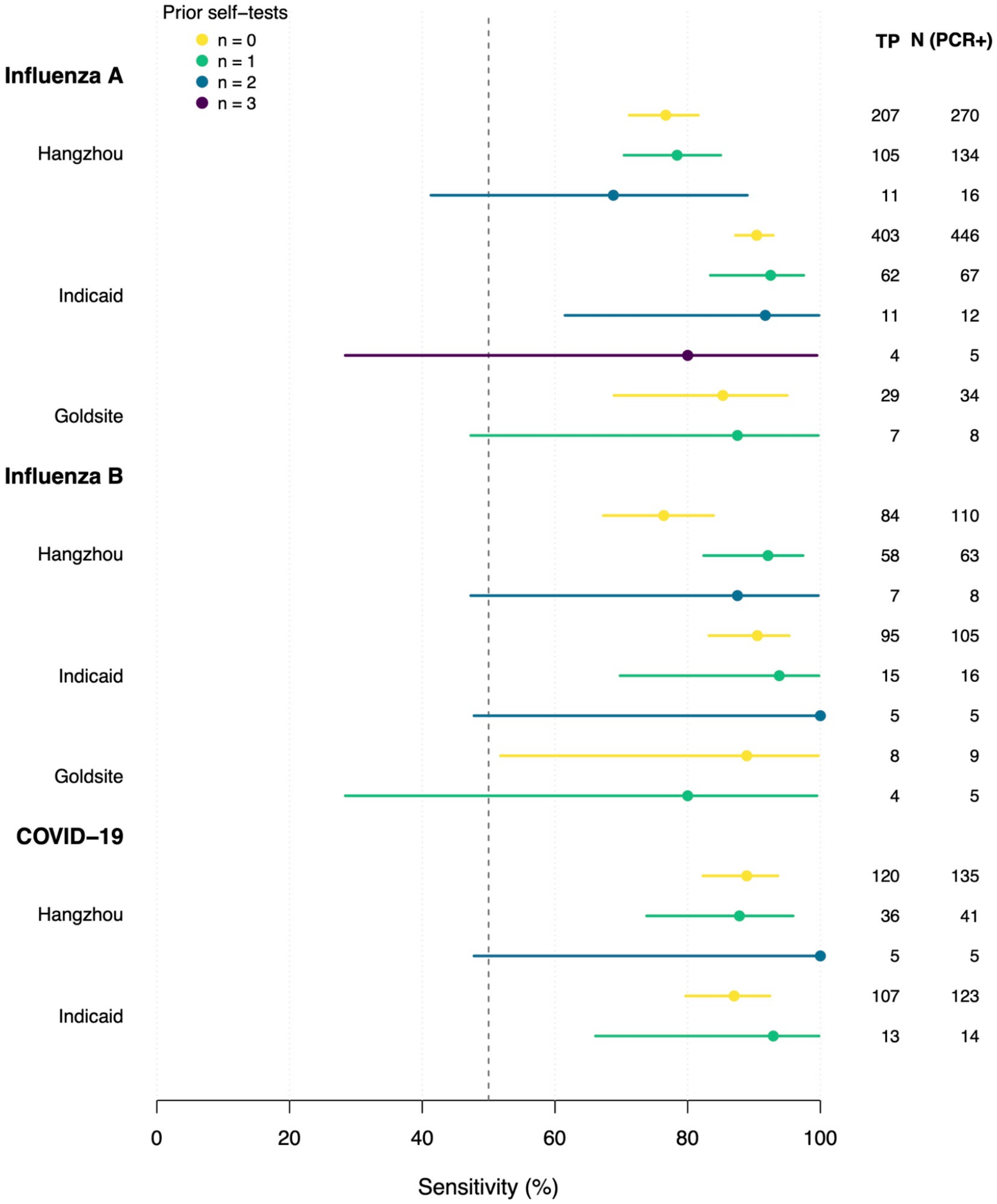


Supplementary Figure S1. Sensitivity of LFT for influenza A, influenza B and SARS-CoV-2, stratified by the number of prior self-tests performed before seeking care at the outpatient department. Points and horizontal lines show point estimates and 95% confidence intervals and the horizontal dotted line indicates a sensitivity of 50%. Strata with fewer than 5 RT-PCR positive samples were excluded. TP = true positives; N (PCR+) = number of RT-PCR positive samples in the stratum.
